# Perceiving and Navigating Visual Contrast in the Built Environment: A Qualitative Focus Group of Older Adults with and without Contrast Sensitivity Impairment

**DOI:** 10.64898/2026.12.16.26370669

**Authors:** Sara A. Harper, Karah E. Lawrence, Hailey N. Hicks, Jordan Pilato, Satyaki Roy, Howard Chen

## Abstract

Impaired contrast sensitivity raises fall risk in older adults, and the built environment is modifiable. This qualitative sub-study of a stairway contrast-marking trial (ClinicalTrials.gov NCT07337317) asked how community-dwelling adults 65 and older perceive and negotiate visual contrast, with and without contrast sensitivity impairment (≤ 1.55 log contrast sensitivity [logCS]). Three focus groups (N = 18) were analyzed thematically. Both groups raised the same concerns, but those with impairment described adapting more deliberately: counting steps, carrying lights, modifying their stairs. Six themes were developed. Participants prioritized luminance over color and described stair negotiation as automatic, disrupted by irregular marking and distraction.

## Introduction

Falls are a leading cause of injury, loss of independence, and reduced quality of life among older adults, and the risk is substantially elevated in those with visual impairment, by as much as two to three times relative to peers with unimpaired vision (Masud & Morris, 2001). Vision impairment is common in later life: 27.8% of adults aged 71 years and older have vision impairment, and roughly 10% have contrast sensitivity (CS) impairment, rising to 22.6% among those aged 85 and older (Killeen et al., 2023). Incidence of CS impairment is also high: in the Beaver Dam Offspring Study, the 10-year cumulative incidence was 24.8% overall and 66.3% among adults aged 65 to 84 at baseline (Paulsen et al., 2018), and CS declines with age at all spatial frequencies, most steeply at higher frequencies (Sia et al., 2013). Incidence has fallen across birth cohorts even as it continues to rise with age within each cohort (Paulsen et al., 2021). Reduced CS is further associated with frailty (Amir et al., 2021) and with increased risk of cognitive impairment or dementia a decade later (Ward et al., 2018).

Stairways are among the most hazardous features of the built environment for older adults with low vision, because safe negotiation depends on visual information used to plan and adjust foot placement and clearance at step tread edges (Foster et al., 2014; Hamel et al., 2005; Saftari & Kwon, 2018). Reduced CS, more than distance visual acuity, appears to shape how individuals interact with these edges (Harper et al., 2026), and difficulty resolving step boundaries compounds fall risk (Mehta et al., 2022; Wood et al., 2011). Low CS also independently predicts incident mobility disability, defined in part as the inability to climb a flight of stairs unsupported (Deshpande et al., 2014).

Conversely, high-contrast tread-edge markings can improve foot clearance and reduce fall risk (Bjelica et al., 2021; Foster et al., 2014; Hamel et al., 2005), and the placement and frequency of such markings, whether on every step or only on the most safety critical steps, remain an open design question (Cohen & Sloan, 2016; Templer et al., 1985). Psychophysical studies of the visual accessibility of built spaces have further shown that the luminance contrast at a step edge is a primary cue for recognizing steps, and that a step down is consistently harder to detect than a step up, a dangerous mismatch because a missed step down can precipitate a fall (Bochsler et al., 2013; Legge et al., 2010).

These issues are usefully understood through an environmental gerontology lens. In Lawton and Nahemow’s ecological model of aging, behavior and well-being reflect the fit between personal competence and environmental press (Lawton & Nahemow, 1973). In these terms, optimizing contrast and lighting lowers environmental press and supports aging in place, a central concern of aging and environment scholarship (Wahl et al., 2012).

Most evidence in this area is quantitative and laboratory-based, measuring kinematics such as heel and toe clearance under manipulated stair appearance (Bjelica et al., 2021; Foster et al., 2014; Hamel et al., 2005). Far less is known about how older adults themselves notice, interpret, and act on visual contrast as they move through homes, neighborhoods, and public spaces. Qualitative inquiry suits this question and has precedent in low-vision research grounded in the person-environment interaction. Barstow and colleagues found that the home-safety concerns of older adults with vision loss fell into five categories: lighting, contrast, visual distractions, glare, and compensation strategies, only part of which standard home-safety assessments captured (Barstow et al., 2011; see also Blaylock et al., 2015, on daily living and community mobility). Understanding these first-person accounts is essential if stairway design is to be genuinely inclusive, that is, responsive to the range of vision older adults actually have, rather than derived solely from biomechanics.

This study is the qualitative sub-study of a larger laboratory trial evaluating the frequency of stairway contrast markings and their effect on foot clearance in older adults with and without CS impairment (ClinicalTrials.gov NCT07337317). The parent trial’s second aim is to determine participants’ experiences and perceptions of stair contrast markings; the present focus-group study addresses that aim and broadens it from the laboratory staircase to the everyday built environment. The objective of this study was to explore how community-dwelling older adults, including those with CS impairment, perceive and negotiate visual contrast in their daily environments, and to translate these accounts into implications for inclusive, aging-friendly design. Focus groups with participants from the parent trial, analyzed thematically, were expected to specify which environmental features older adults actually rely on, in terms that can be carried into design guidance and tested against the clearance outcomes of the parent trial.

## Methods

### Study design and reporting

This study used a qualitative descriptive design with reflexive thematic analysis, a qualitative approach for identifying and interpreting patterns of shared meaning across a dataset, framed by the person-environment interaction (Lawton & Nahemow, 1973), to explore older adults’ experiences and perceptions of visual contrast in the built environment. The focus group was an optional, opt-in sub-study within a laboratory trial of stairway contrast-marking frequency; ethical approval and trial registration are reported below. Reporting follows the Consolidated Criteria for Reporting Qualitative Research (COREQ; Tong et al., 2007), and a completed COREQ checklist is provided as a supplementary file.

### Setting and context

Focus groups were conducted at the Healthy Age-Related Physical function & Ergonomics/Exercise Research (HARPER) Laboratory at The University of Alabama in Huntsville, the same site as the parent trial. All participants had completed the main laboratory protocol (ascending and descending an instrumented six-step staircase under varying step edge contrast marking frequencies and lighting levels) before taking part in a focus group, and therefore had direct, recent experience of the contrast conditions under discussion. Focus groups took place a mean of 38 days (SD 28; range 7 to 113) after the laboratory visit. The protocol comprised eight conditions: four marking frequencies (no markings; markings on every step; markings on the first and last steps only; and markings on steps 1, 2, 5, and 6), each presented under standard and low lighting. The no-markings condition under standard lighting was administered first to every participant as a fixed anchor, and the remaining seven conditions were counterbalanced across participants. Participants therefore spoke from experience of every marking frequency they were asked to compare in the discussion guide.

### Participants and recruitment

#### Parent Trial Recruitment and Eligibility

The parent trial recruited from January 2026 to November 2026 by direct and indirect methods: flyers and presentations through local community partnerships serving older adults, self-referral in response to those materials, and word of mouth among people already enrolled. Interested individuals completed a screening by telephone or through an online Qualtrics screener. Eligibility required age 65 or older, independent travel in the community (including stairways) more than twice per week, and willingness to ascend and descend a staircase with rest provided. Age 65 is the federal threshold for older Americans used by the National Institute on Aging (Federal Interagency Forum on Aging-Related Statistics, 2024). Exclusions were severe rheumatologic or orthopedic disease, such as awaiting joint replacement or active inflammatory disease, and lower-body musculoskeletal injury or joint replacement within six months of enrollment. Ninety-eight screening records were completed for 97 distinct individuals; 67 participants enrolled and 65 completed the laboratory protocol. CS was measured at the laboratory visit and used to assign groups: logCS ≥ 1.60 for normal CS and logCS ≤ 1.55 for impairment.

#### Participant Characteristics and CS Classification

Participants in the focus groups were also enrolled in the parent trial. The sample included older adults with normal CS (> 1.55 logCS) and CS impairment (≤ 1.55 logCS, 2 SD below the normative mean; Killeen et al., 2023; Paulsen et al., 2021). CS was screened with the Ridgevue Vision tablet test, the instrument used for the vision measures in the National Health and Aging Trends Study, administered monocularly with habitual correction, so these values and national prevalence estimates share both the instrument and the 1.55 logCS boundary (Centers for Disease Control and Prevention, n.d.). The parent trial classifies by the worse eye and national estimates by the better-seeing eye: 33% of trial participants fell below 1.55 logCS in the worse eye but 17% in the better eye (focus group subsample: 22% and 6%), so the impairment group reported here is not equivalent to the impaired population in national estimates.

#### Focus Group Recruitment and Participation

Participation in the focus group was voluntary, offered as an optional sub-study at the initial laboratory visit, and did not affect trial participation or compensation. Those who consented were invited by email once a block of sessions was scheduled; recipients were blind copied so no participant could identify another, and they were offered a choice of dates and times. Sessions were held on April 27, May 5, and September 29, 2026, with a fourth on October 13, 2026. Participants received no additional compensation for attending a focus group. Forty-four consented and indicated willingness: 18 attended one of the three sessions reported here, and 5 attended a fourth session, which produced no usable recording. Of the remaining 21, 14 did not respond to the scheduling invitation, and 7 could not attend a time offered. No participant withdrew after attending.

#### Focus Group Sample and Session Procedures

Across the three sessions, 18 older adults participated (six per group), all of whom were linked to the trial dataset through the study screening and enrollment records. The sample comprised eleven participants in the normal CS (control, > 1.55 logCS) group and seven in the CS impairment (≤ 1.55 logCS) group. Table 1 summarizes participant characteristics, and Table 2 summarizes vision screening results. The groups differed in CS rather than distance acuity: worse-eye log CS differed by 0.22 log units between groups, whereas worse-eye acuity differed by only 0.08 logMAR, so participants in both groups had normal or near-normal acuity. In the impairment group, only one participant fell below the 1.55 logCS criterion in the better eye, so most met the impairment threshold in one eye rather than both (group means, better eye: 1.64 logCS).

**Table 1.** Characteristics of focus group participants.

| **Characteristic** | **FG1 (n = 6)** | **FG2 (n = 6)** | **FG3 (n = 6)** | **Total (N = 18)** |
|---|---|---|---|---|
| Age, years (M ± SD) | 68.8 ± 1.7 | 69.5 ± 3.7 | 74.3 ± 5.9 | 70.9 ± 4.6 |
| Age, range (years) | 66–71 | 65–75 | 66–81 | 65–81 |
| Female, n (%) | 2 (33%) | 3 (50%) | 3 (50%) | 8 (44%) |
| Normal contrast sensitivity/control (> 1.55 logCS), n (%) | 3 (50%) | 4 (67%) | 4 (67%) | 11 (61%) |
| Contrast sensitivity impairment (≤ 1.55 logCS), n (%) | 3 (50%) | 2 (33%) | 2 (33%) | 7 (39%) |
| Race, White, n (%) | 4 (67%) | 5 (83%) | 4 (67%) | 13 (72%) |
| Race, other, n (%)<sup>a</sup> | 2 (33%) | 1 (17%) | 2 (33%) | 5 (28%) |
| Ethnicity, Not Hispanic, n (%)<sup>b</sup> | 5 (83%) | 6 (100%) | 6 (100%) | 17 (94%) |
| Any self-reported eye condition, n (%) | 2 (33%) | 5 (83%) | 4 (67%) | 11 (61%) |
| Uses corrective lenses, n (%) | 2 (33%) | 2 (33%) | 6 (100%) | 10 (56%) |
| STEADI total score (M ± SD) | 1.2 ± 1.6 | 0.3 ± 0.5 | 0.7 ± 1.0 | 0.7 ± 1.1 |
| STEADI ≥ 4 (safety harness required), n (%)<sup>c</sup> | 1 (17%) | 0 (0%) | 0 (0%) | 1 (6%) |

***Note.*** All 18 focus group attendees were linked to trial demographic and vision records. Contrast sensitivity group is the trial's a priori assignment (impairment ≤ 1.55 logCS in ≥ 1 eye).
<sup>a</sup> Race “other”: FG1 includes one American Indian or Alaska Native and one who selected Other and specified White; FG2 includes one participant reporting White and Asian; FG3 includes one Black or African American participant and one who selected Other and specified Italian.
<sup>b</sup> Ethnicity was not recorded for one FG1 participant.
<sup>c</sup> STEADI = Stopping Elderly Accidents, Deaths & Injuries fall-risk checklist; a score ≥ 4 required use of the SafeGait safety harness. STEADI total scores ranged from 0 to 4 across the sample (median 0), with a single participant scoring ≥ 4; the focus-group sample therefore reported low fall risk overall.

**Table 2.** Vision screening results of focus group participants.

| **Vision measure** | **Control (n = 11)** | **CS impairment (n = 7)** | **Total (N = 18)** |
|---|---|---|---|
| Better-eye log contrast sensitivity (M ± SD) | 1.74 ± 0.07 | 1.64 ± 0.15 | 1.70 ± 0.12 |
| Worse-eye log contrast sensitivity (M ± SD) | 1.71 ± 0.06 | 1.49 ± 0.09 | 1.62 ± 0.13 |
| Better-eye visual acuity, logMAR<br>(M ± SD) | −0.02 ± 0.14 | 0.03 ± 0.12 | 0.00 ± 0.13 |
| Worse-eye visual acuity, logMAR (M ± SD) | 0.09 ± 0.16 | 0.17 ± 0.12 | 0.12 ± 0.15 |
| Lens status: no cataract reported, n (%) | 7 (64%) | 3 (43%) | 10 (56%) |
| Lens status: cataract present, n (%) | 2 (18%) | 3 (43%) | 5 (28%) |
| Lens status: pseudophakic (post-surgery), n (%) | 2 (18%) | 1 (14%) | 3 (17%) |

***Note.*** CS = contrast sensitivity. Higher log contrast sensitivity indicates better performance; lower logMAR indicates better acuity. Vision was screened monocularly with the Ridgevue Vision tablet test. Group assignment followed the parent trial’s a priori criterion (impairment ≤ 1.55 logCS in at least one eye), so the worse-eye value defines the groups. Across the sample, worse-eye log contrast sensitivity ranged from 1.30 to 1.80. Lens status is taken from the screening record.

No participant attended more than one session. Sessions continued until the discussion guide was exhausted and the moderator judged that no substantially new topics were emerging. Accounts in the third session reiterated concerns raised in the first two, and no additional themes emerged. A fourth session was scheduled before that judgment was made and was convened with participants who consented and took part as in the preceding sessions, but a recording failure left no usable audio or transcript; that session is excluded from the analysis, the participant count, and Table 1.

### Data collection

The principal investigator (S.A.H.), a female stair navigation researcher and qualitative facilitator, moderated each focus group; no second facilitator or notetaker was present. A semi-structured guide of eleven open-ended questions (Table 3), developed around relevant accessibility and building code concepts (International Code Council, 2017, 2021; U.S. Access Board, 2023), directed participants from general descriptions of the environments they navigate toward increasingly specific topics, including the visual features that support safe movement, cues that distinguish objects and surfaces, situations of poor contrast, features that identify individual steps, the frequency and placement of step markings, the influence of lighting, color-coded warnings, and recommendations for designers and code writers. The focus groups were held in person and audio-recorded via Zoom; sessions lasted approximately 75, 49, and 41 minutes.

**Table 3.**
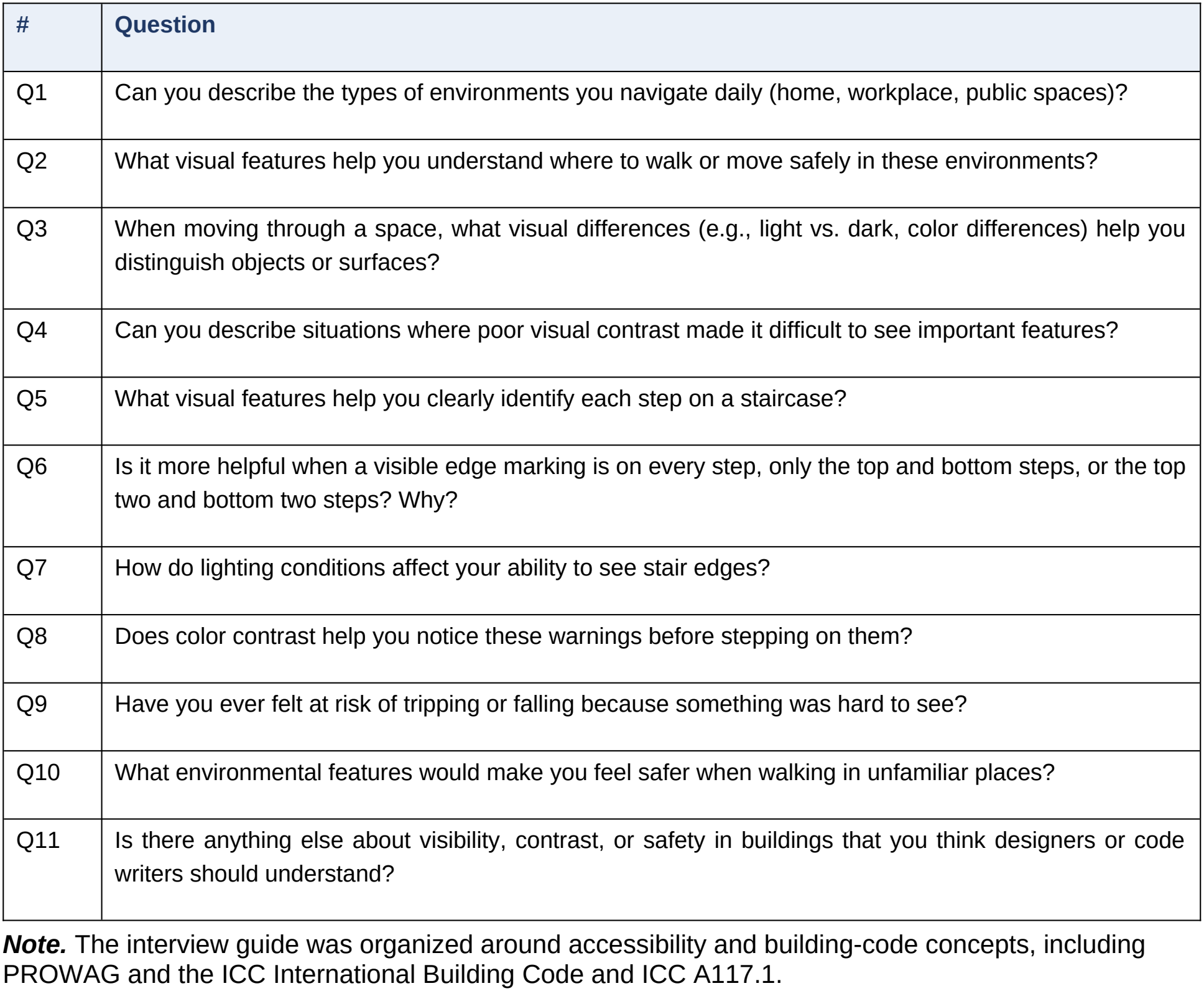
Focus group interview guide questions.

| **#** | **Question** |
|---|---|
| Q1 | Can you describe the types of environments you navigate daily (home, workplace, public spaces)? |
| Q2 | What visual features help you understand where to walk or move safely in these environments? |
| Q3 | When moving through a space, what visual differences (e.g., light vs. dark, color differences) help you distinguish objects or surfaces? |
| Q4 | Can you describe situations where poor visual contrast made it difficult to see important features? |
| Q5 | What visual features help you clearly identify each step on a staircase? |
| Q6 | Is it more helpful when a visible edge marking is on every step, only the top and bottom steps, or the top two and bottom two steps? Why? |
| Q7 | How do lighting conditions affect your ability to see stair edges? |
| Q8 | Does color contrast help you notice these warnings before stepping on them? |
| Q9 | Have you ever felt at risk of tripping or falling because something was hard to see? |
| Q10 | What environmental features would make you feel safer when walking in unfamiliar places? |
| Q11 | Is there anything else about visibility, contrast, or safety in buildings that you think designers or code writers should understand? |

***Note.*** The interview guide was organized around accessibility and building-code concepts, including PROWAG and the ICC International Building Code and ICC A117.1.

Recordings were transcribed from the automated captions, checked against the audio, and lightly edited for readability. Because each session was captured on a single room microphone, the automated captions attributed all speech to one channel. Speakers were therefore reconstructed after transcription by matching self-described characteristics given during the introductions (home and stair configuration, daily environments, and activities) to the screening and enrollment records, supported by instances in which the moderator addressed a participant directly. This procedure supports the group comparison reported below, but rests on content rather than acoustic speaker identification; quotations are labeled by focus group only.

### Data analysis

Transcripts were analyzed using reflexive thematic analysis following Braun and Clarke’s six-phase approach: familiarization, generating initial codes, constructing candidate themes, reviewing themes against the data, defining and naming themes, and producing the report (Braun & Clarke, 2006). Coding was primarily inductive and semantic, with latent interpretation during theme development. Coding and theme development were conducted in NVivo 15 (Lumivero, Denver, CO, USA). The first author carried out the coding. Consistent with reflexive thematic analysis, coding was treated as an interpretive act rather than a reliability exercise, so inter-coder agreement statistics were neither sought nor calculated (Braun & Clarke, 2019); the coding framework and developing themes were instead reviewed and discussed with the co-authors. Themes were examined for consistency across the three groups and for differences between participants with and without CS impairment and across log CS treated as a continuous measure, using the reconstructed speaker attribution described above.

### Rigor and trustworthiness

Trustworthiness was supported by an established analytic method, an audit trail of code and theme development, and quotations to ground each theme in the data. Transcripts were not returned to participants for comment or correction, and formal member checking was not undertaken.

### Ethical approval

The University of Alabama in Huntsville Institutional Review Board approved the study (#0011), and it was registered at ClinicalTrials.gov (NCT07337317). All participants provided written informed consent, which explicitly described the optional focus group, before participation.

## Results

Across the three focus groups, participants described stair and pathway safety not as a function of any single feature but as the product of lighting, contrast, and predictability acting together, filtered through age-related changes in how quickly the visual system adapts. Six themes emerged; they were consistent across the three sessions, with differences in emphasis rather than substance (Table 4). Because CS is the organizing question of the design, the comparison between participants with and without impairment is reported first, before the themes it draws on.

**Table 4.** Themes and illustrative content.

| **Theme** | **Key content** |
|---|---|
| **1. Lighting and contrast as one system** | Luminance over hue; light-dark interaction (more light, less contrast needed); slowed adaptation to bright-dark transitions with age |
| **2. Reading the step edge** | Monochrome / gray-on-gray erases steps; crisp hardline nosing; bullnose distorts depth; riser-tread differentiation; the last step and transitions |
| **3. Regularity, automaticity, and the limits of familiarity** | Stair walking as an overlearned, automatic pattern; routine builds confidence while unfamiliar or reversed routes raise risk; irregular marking, step geometry, or diverted attention disrupts the pattern; inconsistent marking felt less secure than none; long flights need a mid-flight cue; minority view that a repeating run of three at each end establishes cadence |
| **4. Beyond vision: structure, texture, multisensory** | Handrails essential; solidity vs. open risers/vertigo; texture and friction; wet surfaces as the dominant slip hazard |
| **5. A variable, unpredictable world** | Variation by place, venue, weather, season, and time of day; value of learned transferable cues |
| **6. Adapting and designing for aging bodies** | Personal aids (flashlights, poles, motion sensors); cost/maintenance trade-offs; test designs with older adults and children |

### Reports of participants with and without CS impairment

Because the design set participants with CS impairment alongside those without, the analysis asked whether the two reported differently, reading the accounts against log CS as a continuous measure as well as against the grouping. They did not differ in kind. Worse-eye scores ranged from 1.30 to 1.80 logCS (mean 1.62, SD 0.13) and better-eye scores from 1.50 to 1.95, a span of half a log unit. Group membership follows the parent trial’s enrollment criterion, so the groups cannot overlap: the comparison is between the lower and upper parts of one narrow range, not between populations differing widely in vision. Read as a continuum, worse-eye scores step by 0.05 log units from 1.45 to 1.80, with one isolated value at 1.30, and three of the seven participants in the impairment group scored exactly 1.55, one step from the boundary. Interocular difference was negligible for most (median 0.05) but reached 0.65 in one case. Every theme drew on both groups and on accounts from across the range.

Participants near the lower end of the range, at 1.55 logCS and below in the worse eye, gave the most detailed accounts of adaptation between bright and dark: one described switching on interior lights before leaving the house because, returning from daylight, he could not cross his own garage until his eyes adjusted, and another, at 1.45 logCS, described eyes that do not accommodate quickly enough when moving from a bright exterior into a stairwell. Deliberate compensatory practice clustered in the same band: scanning for a contrast boundary between adjacent surfaces (1.45), staining alternate treads at home to make a confusing flight readable (1.50), counting the steps in familiar flights and using a phone light at night (1.55), and asking a companion for a hand on stadium steps (1.55). It wasn’t confined to that: a participant at 1.75 logCS in both eyes carried a pocket light when traveling. Both accounts of giving ground to a setting came from the lowest values: one at 1.30 logCS, who no longer takes seats in the upper arena levels, and one at 1.50, who moves to the side of a wide, dark flight to stay within reach of a rail.

Accounts from the middle and upper part of the range, 1.60 to 1.80 logCS, more often took the form of general design argument. The regularity account presented below as Theme 3 was articulated most fully by a participant at 1.65 logCS, who described a lifetime of training that reduces stair cues to the instinctual level, so that varying contrast, marking, or step interval disrupts the movement program already running. The minority position favoring a repeating run of three marked steps at each end (1.60) and the judgment that lighting mattered more than contrast across the trial conditions (1.65) came from the same part of the range. The corresponding failure case came from below the criterion: a participant at 1.45 logCS described forming an expectation of step geometry, moving in that gait, and catching a toe on the riser when the expectation proved wrong. The difference therefore lay in how insistently participants described adapting rather than in what they noticed, and it was a gradient rather than a boundary, consistent with the mild and largely asymmetric impairment here (Table 2). Participants with bilateral contrast loss, or scores well below this range, might report differently.

### Theme 1. Lighting and contrast operate as one interacting system

Participants repeatedly framed lighting and contrast as interdependent rather than separate. When reliable light cannot be guaranteed, add contrast, whereas ample, reliable light reduces the need for additional contrast. Participants also stressed that luminance, that is, light versus dark, matters more than hue, and that the ability to adapt between bright and dim conditions slows with age, making transitions (for example, entering a dim stairwell or garage from bright sun) a distinct hazard. This hierarchy was stated most directly by a participant recalling the laboratory conditions, who judged lighting to be the decisive factor and contrast to be effective only once lighting was sufficient, as under standard lighting. Participants asked for even moderate light at every step rather than bright, localized light that produces glare.

> *The darker it gets, the less you can pick up color, so light versus dark is much more important than color differences. (Focus group 2)*
>
> *The more lighting, the less contrast you need. (Focus group 2)*
>
> *Even when I take my sunglasses off, I can’t see anything for a bit, and my eyes take longer to adjust. (Focus group 1)*
>
> *My experience here is that lighting was paramount; it is the most important factor you varied. Contrast did not matter as much, because the lighting determined even the effectiveness of the contrast. (Focus group 3)*
>
> *A mellow light works best. All you need is to see them; you do not need a spotlight. (Focus group 3)*

### Theme 2. Reading the step edge

The clearest contrast failures described were monochrome surfaces on which one step melds into the next: dark-stained wide stairs and older gray concrete steps that “didn’t look like there were any steps.” Participants favored a crisp, hardline marking at the leading edge of the tread and warned that markings wrapping over a rounded (bullnose) edge distort depth perception. Differentiating the vertical riser from the horizontal tread by color and the special danger of misjudging the final step recurred in all three groups. Participants also described the nosing strip as a firm, felt target for foot placement, while cautioning that a raised strip can catch the tread of a running shoe.

> *It was a complete lack of contrast, all gray; it didn’t look like there were any steps*. *(Focus group 1)*
>
> *Something on the edge, but only the top edge, not curved. If it goes over, that messes with your depth perception. (Focus group 2)*
>
> *I sometimes think I’ve finished the last step and I haven’t or think there’s one more and there isn’t. (Focus group 2)*
>
> *Those strips will catch on a typical running shoe tread. They can be good, but they can also be dangerous. (Focus group 3)*

### Theme 3. Regularity, automaticity, and the limits of familiarity

Familiarity did much of the safety work: participants navigated known stairs and routes with confidence, but risk rose sharply when routine broke down, whether at an unfamiliar venue or even on a familiar route walked in reverse. Participants valued consistent step dimensions and marking patterns; notably, participants who recalled the trial markings as irregular (one described two marked steps followed by one) reported reduced felt security. For longer flights, marking only the top and bottom was judged insufficient without a mid-flight cue. Participants in the third session articulated a mechanism: stair walking is an overlearned, largely automatic pattern, so variation in contrast, marking, or step geometry disrupts the motor program already running, as does anything that diverts attention near a staircase. A related argument, voiced in the second session, produced a minority position on marking density, holding that a short, repeating run of three marked steps at each end established cadence more effectively than a single marked pair.

> *Because I’m so used to going one way, going the other way it’s a new trail, and I have to think about where to walk. (Focus group 1)*
>
> *When you had two strips and then one strip, I just didn’t feel as secure in what I was doing. (Focus group 1)*
>
> *Beyond twelve or so steps, two at the top and two at the bottom isn’t enough; you’d need one in the middle. (Focus group 1)*
>
> *You have been trained over the better part of a lifetime to reduce environmental cues to the instinctual level. When you vary the contrast, or the marking, or the step interval, that is a disruption to the program that says you are going to make a regular movement. (Focus group 3)*
>
> *My wife’s attention went totally to the dog, and zero to the next three steps, and she missed them. It is anything that breaks up that interval. (Focus group 3)*
>
> *The top three and the bottom three gets you into a pattern more than the top two or the bottom two. You know what is coming after three. (Focus group 2)*

### Theme 4. Beyond vision: structure, texture, and multisensory cues

Physical structure mattered as much as visual information. Handrails were described as essential, most emphatically by a participant who relies on them for balance, and open risers, gaps in wooden walkways and bridges, and wide or open stairwells provoked vertigo and avoidance, with several participants no longer using upper-level stadium seating. “Solidity to the surface” captured a shared preference for enclosed, solid, well-railed structures. Participants valued texture and slip resistance as cues felt underfoot, and wet surfaces were the dominant fall trigger.

> *Handrails and contrast are very important to me. (Focus group 1)*
>
> *The worst thing about those wide stairs is there are no handrails, and coming down is a problem. (Focus group 2)*
>
> *Textured concrete is very helpful; slick concrete, when wet, gives no grip. (Focus group 2)*

### Theme 5. A variable, unpredictable world

Participants emphasized how much conditions vary from place to place and moment to moment: curb to curb, city to city, house to house, and, for the many active outdoor participants, by weather, season, and time of day. This variability made unfamiliar environments especially demanding and reinforced the value of learned, culturally consistent cues (for example, yellow for caution) that transfer across settings.

> *When you go to another city, it’s different; the biggest thing is just being able to see. (Focus group 2)*
>
> *Sunlight and shadows change with the season and time of day, so lighting makes a big difference. (Focus group 1)*

### Theme 6. Adapting and designing for aging bodies

Participants volunteered a toolkit of low-cost personal adaptations (pocket and phone flashlights, motion sensor lights, walking poles, taking cues from the person ahead, and choosing wide over narrow stairs) that reveal where the built environment currently falls short. They were pragmatic about implementation, weighing the cost and maintenance of premium solutions such as integrated stair lighting, and their strongest recommendation was experiential: designers and code writers should account for aging vision and test spaces alongside the people who will use them.

> *I carry a little dollar-store light in my purse, and it’s saved me from tripping in a lot of hotel rooms. (Focus group 2)*
>
> *There’s a trade-off there: time, money, and benefit. (Focus group 2)*
>
> *They ought to get out and walk different areas, or take an elderly person or a child. (Focus group 2)*

## Discussion

Participants with and without CS impairment reported the same concerns, and what separated them was how insistently they described adapting to the environment rather than what they noticed in it. Viewed through the ecological model of aging, their accounts describe a continual negotiation of environmental press: where visual competence is reduced, low-contrast and dimly lit stairs raise the press on the person, and contrast, lighting, and structural cues are the levers that restore a workable person-environment fit (Lawton & Nahemow, 1973; Wahl et al., 2012). These findings align with the parent trial’s rationale (ClinicalTrials.gov NCT07337317): participants’ emphasis on luminance over tread-edge visibility and their concern with the final step and with transitions on and off a staircase align with evidence that the first and last steps are visually critical during descent (Cohen & Sloan, 2016; Templer et al., 1985). It also aligns with low-vision psychophysics, where luminance contrast at transitions is a primary step recognition cue and steps down are harder to detect than steps up (Bochsler, 2013; Bochsler et al., 2013). That participants judged contrast effective only once lighting was adequate suggests that performance measured under favorable light understates the difficulty of the conditions where people actually struggle.

The themes developed here align closely with, and extend, the qualitative low-vision literature that anchors this work. Barstow and colleagues’ (2011) interviews with older adults about home safety addressed five categories (lighting, contrast, visual distractions, glare, and compensation strategies), each of which recurs here: lighting and contrast dominate Themes 1 and 2; glare and distraction appear as the double-edged role of reflection; and compensation strategies constitute Theme 6. This study extends that home-focused account into vertical circulation and the wider community and adds predictability and the specific hazard of the final step (Barstow et al., 2011; Blaylock et al., 2015).

The findings also speak directly to an unresolved design question: how frequently step edges should be marked (Cohen & Sloan, 2016; Templer et al., 1985). Participants did not converge on a single rule; instead, they articulated a context-dependent logic in which consistency, flight length, lighting, and setting (indoor versus outdoor, standard versus non-standard construction) determine the appropriate marking density. Their observation that inconsistent marking patterns undermined confidence is a novel, actionable insight for both the parent trial’s condition design and real-world specification. They also supplied a testable mechanism: if stair walking is overlearned and largely automatic, marking works as a predictable cue rather than decoration, and irregularity in marking, step geometry, or attention is itself the hazard. That aligns with the majority preference for marking every step and the minority argument for a short repeating run at each end, since both establish a pattern and predict a clearance cost for inconsistent markings.

Three implications follow for inclusive, aging-friendly design. First, lighting and contrast should be specified together and in measurable terms (luminance contrast, light reflectance value) rather than by color, so that specifications map onto building codes (e.g., International Building Code §1011.5.4; ICC A117.1; PROWAG R408.6). Second, design should protect the highest-risk moments, transitions, and the last step, and provide handrails, slip-resistant texture, and solid structure alongside visual contrast. Third, and most emphatically in participants’ own words, design and code development should be tested experientially with older adults and those with low vision, consistent with universal design and with the case for environments that lower environmental press (Wahl et al., 2012). The findings also complement evidence that CS deficits are associated with reduced and more fragmented physical activity (Almidani et al., 2024). If poorly designed environments discourage safe mobility, the consequences may extend beyond acute fall risk to activity and independence, making the built environment a plausible target for supporting aging in place.

### Strengths and limitations

A strength is that the groups are grounded in participants’ immediate, shared experience of the laboratory conditions, with and without CS impairment. Limitations include a single site and a modest sample of active, community-dwelling volunteers, which may limit transferability; the principal investigator served as moderator, which may have introduced social desirability effects; the sample leaned toward normal CS (eleven of eighteen); impairment was largely asymmetric, since only one participant fell below the 1.55 criterion in the better eye, so these accounts may not reflect the experience of bilateral contrast loss; the 1.55 logCS criterion is from epidemiological research rather than a cut point validated for stair negotiation, and, because the screening test scores in 0.05 log steps, three of the seven participants in the impairment group scored exactly 1.55 logCS in the worse eye. Moreover, because the unmarked condition under standard lighting was administered first to every participant, accounts of unmarked stairs rest on a first traversal of an unfamiliar staircase.

## Conclusion

Older adults experience stair and pathway safety as the joint product of lighting, contrast, and predictability, interpreted through age-related changes in visual adaptation and ongoing negotiation of person-environment fit. They prioritize light-versus-dark contrast, crisp step-edge legibility, consistency, and protection of transitions and the final step, and they call for designs tested with the people who will use them. These experiential findings complement the parent trial’s biomechanical aims and support inclusive, code-transferable stairway specifications. Framed against the epidemiology, the priorities apply far more broadly than to a visually impaired minority, and stairways designed only for present-day vision will underserve the same users over a building’s lifespan. Both these accounts and the wider literature indicate that the consequences of reduced CS surface under degraded rather than favorable lighting. Specifying lighting and step-edge contrast together, and evaluating them where people actually struggle, could positively impact future design.

## Acknowledgments

The authors thank the older adults who gave their time to the focus groups and to the parent trial, including the participants in the fourth session whose discussion was lost to an equipment failure and whose contributions are therefore not represented in these findings. The authors also thank the community partners who supported recruitment and the laboratory staff who assisted with scheduling and data collection.

## Declaration of generative AI use

The authors used Claude (Anthropic, Opus 4.5-5) during manuscript preparation to draft and edit text, to check the manuscript against reporting and style requirements, and to assemble the descriptive tables from the de-identified study dataset. The tool was used because it reduced the time required for drafting and formatting tasks that the authors then verified. Generative AI was not used to design the study, to collect, code, or interpret the data, or to generate any finding, quotation, or citation. All transcript coding and thematic analysis were performed by the authors. The authors reviewed, verified, and approved all content and take full responsibility for the accuracy and integrity of the work.

## Data availability statement

The codebook, paragraph-level coding map, and study documentation that support the findings of this study are deposited in the NACDA Open Aging Repository at openICPSR, project openicpsr-262112 (https://doi.org/10.3886/E262112V1), under a Creative Commons Attribution 4.0 license. The citation and description are public, with the files released on June 30, 2027. Transcripts are not deposited, in keeping with the confidentiality provisions of the approved protocol.

## Author contributions (CRediT)

Sara A. Harper: conceptualization, methodology, investigation (focus group moderation), formal analysis, writing (original draft), supervision, and project administration. Karah E. Lawrence: investigation and writing (review and editing). Hailey N. Hicks: investigation and writing (review and editing). Jordan Pilato: investigation and writing (review and editing). Satyaki Roy: methodology, data curation, and writing (review and editing). Howard Chen: methodology, resources, and writing (review and editing). All authors reviewed and approved the final manuscript.

